# The impact of Medicaid Expansion on the rate of nationally notifiable STDs, in the 2007-2022 period: A causal inference study

**DOI:** 10.64898/2026.12.18.26370901

**Authors:** Enrique M. Saldarriaga

**Author notes:** **Corresponding:** Enrique M. Saldarriaga.

## Abstract

**Background:** The Affordable Care Act’s Medicaid expansion (ME) was adopted in many states in 2014, with several other states expanding coverage eligibility at various points in time. Numerous studies have examined the relationship between ME and healthcare utilization. However, little work has investigated the relationship between this policy change and outcomes for sexually transmitted diseases (STDs). We conducted a causal inference study to quantify the association between ME and STD case reports per 100,000 people.

**Methods:** Our analytical period spanned 2007 to 2022. Twenty-seven states implemented expansion in 2014 (the immediate expansion group), twelve did the same between 2015 and 2021 (the delayed expansion group), and twelve had not as of 2022 (the never expansion group). We estimated separate models for combinations of disease (chlamydia, gonorrhea, early non-primary & non-secondary syphilis, and primary & secondary syphilis), age groups (15-24, 25-34, and 25-44 years), and sex (female and male), for a total of 24 models. Per 100,000 people STD case reports between 2007 and 2022 were extracted from CDC’s AtlasPlus. Our regressions were minimally adjusted to ensure parallel trends in the pre-treatment period and for cofounding control. Covariates included proportion of people living in poverty and proportion of non-Hispanic White population. To obtain estimates that were robust to heterogenous implementation timing and effects, we used a novel difference-in-difference estimator that allows for heterogeneous treatment adoption timing. Our main analysis included all states (i.e., staggered implementation).

**Results:** We found that ME was associated with a reduction of chlamydia among females aged 25-34 years (−78.9 cases per 100,000 people [95%CI −129.1, −28.8]), gonorrhea cases in both females and males aged 15-24 (−96.7 [95%CI −156.8, −36.5], −73.4 [95%CI −106.1, −40.6]) and 25-34 (−70.5 [95%CI −136.4, −4.6], −51 [95%CI −91.5, −10.5])), and early non-primary non-secondary syphilis among males aged 24-34 (−8.7 [95%CI −18.1, 0.7]) and 35-44(−4.8 [95%CI −10.3, 0.8]). We did not find associations between ME and primary and secondary syphilis among any demographic combinations. We found evidence of shorter treatment lengths being associated with increases in the number of cases for both syphilis outcomes, and longer treatment lengths being associated with negative, more precise reductions across all STDs.

**Conclusion:** Medicaid expansion was associated with decreased case reporting in some age-disease groups, particularly among people younger than 35 years. Lack of uniformity in our results may have resulted from differential care seeking and utilization behavior between STDs and age groups due to differences in symptomology and clinical recommendations. This study expands our understanding of how insurance coverage affects health outcomes and provides hypotheses for further investigation in possible causal pathways.

## Introduction

The Affordable Care Act (ACA), signed into law in March of 2010, included a provision to expand Medicaid’s coverage to all adults with incomes up to 138% of the poverty line.^1,2^ Medicaid is a state and federally-funded, state-administered health insurance program; therefore the decision to adopt Medicaid expansion (ME) was made at the state level, going into effect as early as January of 2014.^2^ The broadening of the eligibility criteria should facilitate greater access to a comprehensive range of medical services, including preventive care, diagnostic testing, and treatment. Thus, it was expected that ME would lead to increased access and utilization of health services for all conditions, especially among the newly covered population, potentially increasing diagnoses of health conditions and engaging in care sooner.

In this study we focused on nationally notifiable sexually transmitted diseases (STDs): chlamydia, gonorrhea, early syphilis, and primary/secondary syphilis.^3^ STDs remain a significant public health challenge with far-reaching implications for individual well-being and population health. In recent years, the United States has seen a resurgence of bacterial STDs, prompting a reevaluation of the factors influencing their prevalence and transmission patterns.^4,5^ While many STDs cases can resolve on their own with little to no consequences, many cases led to long-term sequelae,^6,7^ and high medical costs,^8^ which tend to disproportionally affect low-income people due to lack of timely access to care.^9^ Estimates show that in 2018 STDs led to a total loss of 13,349 quality-adjusted life years (QALYs) due to syphilis^10^, 113,413 and 4,962 due to chlamydia and gonorrhea,^10^ in addition to $1,136 million dollars medical costs across all pathogens,^11^ showing the high health and economic burden associated with STDs.

One of the key mechanisms through which ME can influence the landscape of bacterial STDs is by ensuring continuous health insurance coverage. ME was found to be associated with longer periods of insurance coverage and lower likelihood of experiencing coverage disruptions.^12,13^ Further, ME can re-shape health services utilization in many communities. Traditionally, individuals from lower socioeconomic strata have faced barriers to accessing quality healthcare services.^14,15^ Medicaid expansion aimed to address this disparity by extending coverage to previously ineligible populations, enabling them to seek timely medical care while trying to reduce financial burden. Evidence shows that pregnant people enrolled in Medicaid in the first trimester had higher congenital syphilis screening rates than those enrolled later in pregnancy.^16^ Among people who inject drugs, which are at a higher-risk of syphilis and HIV acquisition, those living in states that expanded Medicaid were less likely to have an unmet need for care than their counterparts in non-expansion states.^17^ Beyond healthcare utilization, the evidence on health outcomes is mostly focused on HIV. In two independent studies, ME was associated with higher HIV screening and access to pre-exposure prophylaxis.^18,19^ A systematic review that included studies performing cross-sectional and before-and-after analyses, found that ME was associated with better HIV outcomes, particularly related to retention in care and viral suppression.^20^ Additional, following a difference-in-difference analysis, Fayaz et al found that ME was associated with higher awareness of HIV status and pre-exposure prophylaxis usage.^21^

The only evidence we found specific to STD outcomes indicates that ME was associated with lower rates of gonorrhea, and no significant effects were reported for other STDs.^21^ In addition to facilitating health services utilization, ME can impact the diagnosis of bacterial STDs. The increased availability of healthcare services can translate into higher rates of STD testing, as individuals are more likely to undergo routine screenings, potentially allowing for diagnosis of asymptomatic infection, followed by swift initiation of treatment. By broadening healthcare access, facilitating earlier diagnosis and treatment, ME has the potential to alter the trajectory of bacterial STD dynamics and subsequent burden.

Even though prior evidence suggests a positive association between ME and healthcare coverage and utilization, evidence of the association between STDs and ME is scarce. Understanding the impact of ME on bacterial STDs is crucial to inform public health efforts designed to contain the spread of the infections and downstream health and economic outcomes. Further, there is potential treatment effect heterogeneity across demographic groups and STDs, so there is a need for granular estimations to obtain a full picture of the ME impact on STD rates. In this study, we use a quasi-experimental design to assess to what extent the policy change was followed by a reduction in each nationally notifiable STDs among males and females aged 15 to 44 years. We estimate the direction and magnitude of effect associated with Medicaid expansion over bacterial STD cases reported.

## Methods

### Definitions and data sources

The outcome variables were reported STD rates for each notifiable bacterial STD, extracted from CDC’s NCHHSTP Atlas Plus for the period 2007 to the latest available year, 2022.^22^ This included chlamydia, gonorrhea, primary and secondary syphilis (characterized by sore(s), fever, and other symptoms), and early non-primary non-secondary syphilis (an infection of syphilis that occurred in the previous 12 months with no signs or symptoms of primary or secondary syphilis at diagnosis).^23^ Another nationally notifiable STD is unknown duration or late syphilis, but we decided against its inclusion due to widespread data unavailability presumably due to data suppression following too few cases in each demographic group and by state. We obtained annual and state-level stratified data for males and females, in the age groups of 15 to 24, 25 to 34, and 35 to 44. This allowed us to estimate the association between ME and rates of each STD pathogen independently for each sex and gender combination group, to better account for the possibility of heterogeneous effects across demographics.

A state was considered treated if it had adopted ME as of December 31, 2022, and not treated otherwise. Treated states were labeled “immediate-expansion” if they implemented ME any time in 2014, or “delayed-expansion” if the adoption occurred at any time between 2015 and 2022. Delayed-expansion states were labeled “not-yet-expanded” during the years preceding adoption of ME. The treatment is a binary variable that takes the value of one in the years each state adopted ME and zero otherwise. Thus, the treatment adoption is staggered, and treatment reversal is not possible. Further, states can be assigned to a treatment group determined by the year of ME adoption (Figure 1). ME adoption date was extracted from the Kaiser Family Foundation.^24^

**Figure 1.**
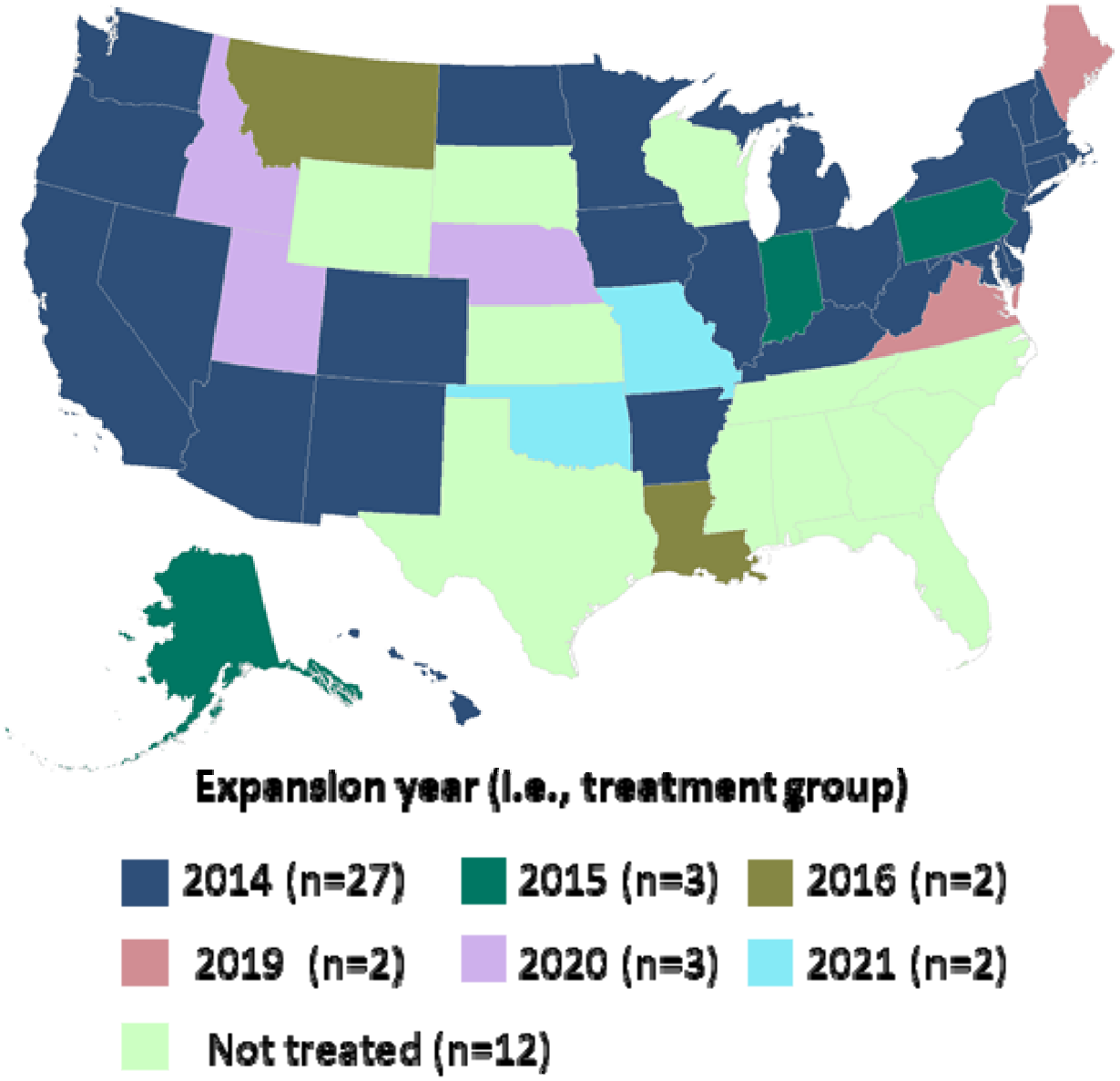
Medicaid expansion states by state as of December 31, 2022.

We included covariates, mainly to control for temporal variations that reduce the comparability across states, thus supporting the validity of parallel trends pre-treatment (i.e., years 2007-2013) between comparison groups. Following evidence on STD frequency associated with social determinants of health,^25–27^ we selected poverty (the proportion of people in a state and year living below the federal poverty line), education (proportion of people whose highest education attainment was lower than high school), and race (proportion of people that are non-Hispanic White). Covariate data was extracted from the American Community Survey (ACS) 1-year for all years except 2020 where we used ACS 5-years because 1-year data was only experimental due to sampling issues during the COVID-19 pandemic.^28^

### Statistical analysis

We employed a difference-in-difference (DiD) methodology to estimate average treatment effects among the treated (ATT). DiD is a well-established econometric approach that compares changes in outcomes pre and post treatment adoption, between treated and control states. This approach helps to isolate the causal effect of ME from confounding factors that may also influence the prevalence of bacterial STDs. By analyzing the pre- and post-expansion periods for both the treatment and control groups, the DiD methodology effectively controls for time-invariant differences between states and captures the differential changes brought about by a policy.^29^ Given the differences in timing of ME adoption, we used a novel ATT estimator, that is robust to treatment effect heterogeneity.^30^ The main advantage of this method is that it estimates ATTs for each treatment group (i.e., states with a common year of ME adoption) which then can be aggregated to obtain the overall ATT. The control group is defined by not treated states regardless of if they will become treated later (i.e., not-yet-treated), which increases the sample size, potentially increasing estimates’ precision.

We fitted independent models for each STD and demographic group to account for potential treatment heterogeneity across STDs (e.g., due to clinical manifestations and potential for long-term sequalae) and sex and age groups (e.g., due to differences in healthcare seeking behaviors, and screening and treatment recommendations). Specifically, we expect to see larger effects (i.e., ME being associated with reductions in STI rates) among women than men given their higher likelihood to seek care.^31^ Regarding age groups, younger people are more likely to get STDs^3^ and to enroll in Medicaid^32^, but less likely to seek care^33,34^, so the expected heterogeneity is ambiguous. Further, across pathogens, we expect chlamydia and gonorrhea to show larger effects than in either syphilis stage, due to the larger number of new infections every year^3^ as well as the diagnosis practices that require one laboratory test instead of two, as is the case of syphilis.^35^ For each model, we report ATT aggregated across treatment groups for the association of ME to STD rates independently for each pathogen and demographic group defined by the interaction of sex and age.

While our main analysis included all treated states regardless of adoption year (i.e., staggered treatment implementation), we also conducted a sensitivity analysis by focusing on immediate-expansion states compared to non-expansion states.

## Results

Twenty-seven states and the District of Columbia adopted ME in 2014 (i.e., immediate-expansion states), twelve did so between 2015 and 2021, and twelve had not adopted ME by the end of 2022 (Figure 1). South Dakota and North Carolina adopted ME in July and December of 2023, respectively, but were considered never-expanded states for this analysis since the cut-off year was 2022. The case report data contained missing values for in Maryland in 2021, for all STD pathogens and demographic groups. Table 1 shows the average rates for each STD in the periods before (2007-2013) and after (2014-2022) possible Medicaid expansion. Appendix 1 shows the averaged time-series of STD rates across immediate-expansion (i.e., adopted ME in 2014) and no-expansion states (i.e., had not adopted ME as of 2022), stratified by sex and age. These two exhibits provide contextual information of the observed differences in STD rates pre and post expansion. We observe an overall increase in STD rates across all pathogens and demographic groups. Further, the increase among immediate-expansion states seems to have a smaller magnitude than no-expansion states.

**Table 1.** Average rates per 100,000 people by Sexually Transmitted Disease (STD) and across sex and age groups combinations, from 2007 to 2013 (prior to Medicaid expansion) and from 2014 to 2022.

| **Sexually Transmitted Disease** | **Sex** | **Age Group** | **Average Rates 2007-2013** | **Average Rates 2014-2022** |
|---|---|---|---|---|
| Chlamydia | Female | 15-24 | 3,177 | 3,370 |
| Chlamydia | Female | 25-34 | 885 | 1,155 |
| Chlamydia | Female | 35-44 | 148 | 253 |
| Chlamydia | Male | 15-24 | 929 | 1,215 |
| Chlamydia | Male | 25-34 | 468 | 752 |
| Chlamydia | Male | 35-44 | 112 | 235 |
| Gonorrhea | Female | 15-24 | 491 | 581 |
| Gonorrhea | Female | 25-34 | 169 | 335 |
| Gonorrhea | Female | 35-44 | 37 | 112 |
| Gonorrhea | Male | 15-24 | 286 | 446 |
| Gonorrhea | Male | 25-34 | 187 | 466 |
| Gonorrhea | Male | 35-44 | 69 | 209 |
| Primary and Secondary Syphilis | Female | 15-24 | 3 | 9 |
| Primary and Secondary Syphilis | Female | 25-34 | 2 | 12 |
| Primary and Secondary Syphilis | Female | 35-44 | 1 | 7 |
| Primary and Secondary Syphilis | Male | 15-24 | 10 | 22 |
| Primary and Secondary Syphilis | Male | 25-34 | 13 | 41 |
| Primary and Secondary Syphilis | Male | 35-44 | 10 | 26 |
| Early Non-Primary, Non-Secondary Syphilis | Female | 15-24 | 4 | 8 |
| Early Non-Primary, Non-Secondary Syphilis | Female | 25-34 | 4 | 12 |
| Early Non-Primary, Non-Secondary Syphilis | Female | 35-44 | 2 | 6 |
| Early Non-Primary, Non-Secondary Syphilis | Male | 15-24 | 7 | 15 |
| Early Non-Primary, Non-Secondary Syphilis | Male | 25-34 | 10 | 36 |
| Early Non-Primary, Non-Secondary Syphilis | Male | 35-44 | 8 | 23 |

*Rates are expressed in cases per 100,000 people are approximated to the nearest integer. The period 2007-2014 is entirely prior to Medicaid expansion (ME), whereas the period 2015 to 2022 includes states that expanded in 2014, between 2015 to 2021, and that never adopted ME.*

We found that overall effect of ME was a reduction of 79 (95% confidence interval [CI] −129, −29) cases of chlamydia per 100,000 among females aged 25 to 34 years, when considering all states that adopted ME between 2014 and 2022 (i.e., staggered implementation), and a slightly smaller reduction of 73 (95%CI −142, −4) in the sensitivity analysis when excluding delayed-expansion states (Table 2). These changes are equivalent to a 6.5% reduction in the average rate of chlamydia in the 2014-2022 period. Further, we observed that the longer duration since expansion, the larger the effect, though these estimates also had wider confidence interval (Appendix 2, page 2). We did not find statistically significant overall effects for other demographic groups for chlamydia.

**Table 2.** Average Treatment Effects (ATT) of the adoption of Medicaid expansion for each STD and sex and age groups combination.

| **Indicator** | **Sex** | **Age group** | **All States (staggered implementation)** | **Excluding delayed expansion states** |
|---|---|---|---|---|
| **Chlamydia** | Female | 15-24 | -120.5 (95%CI -263.7, 22.8)* | -72.6 (95%CI -237.5, 92.3) |
|  | Female | 25-34 | -78.9 (95%CI -129.1, -28.8)** | -73.2 (95%CI -142.2, -4.1)** |
|  | Female | 35-44 | -5.3 (95%CI -28.7, 18.1) | -6.7 (95%CI -41.7, 28.3) |
|  | Male | 15-24 | -41.8 (95%CI -112.2, 28.6) | -69.6 (95%CI -168.7, 29.4) |
|  | Male | 25-34 | -30.1 (95%CI -68.8, 8.6) | -35.4 (95%CI -93.2, 22.4) |
|  | Male | 35-44 | 2.8 (95%CI -20.5, 26.2) | 9.4 (95%CI -13.8, 32.6) |
| **Gonorrhea** | Female | 15-24 | -96.7 (95%CI -156.8, -36.5)** | -100.3 (95%CI -180, -20.6)** |
|  | Female | 25-34 | -70.5 (95%CI -136.4, -4.6)** | -68.3 (95%CI -147.2, 10.6)* |
|  | Female | 35-44 | -19.2 (95%CI -52.3, 13.8) | -16.1 (95%CI -52.8, 20.6) |
|  | Male | 15-24 | -73.4 (95%CI -106.1, -40.6)** | -81.6 (95%CI -130.6, -32.6)** |
|  | Male | 25-34 | -51 (95%CI -91.5, -10.5)** | -51.5 (95%CI -106.2, 3.1)* |
|  | Male | 35-44 | -10.6 (95%CI -40.6, 19.4) | -2.6 (95%CI -34.1, 28.9) |
| **Primary and Secondary Syphilis** | Female | 15-24 | -6.1 (95%CI -14.3, 2) | -3.5 (95%CI -8.8, 1.8) |
|  | Female | 25-34 | -6 (95%CI -16.1, 4.1) | -3.7 (95%CI -12.3, 4.9) |
|  | Female | 35-44 | -1.2 (95%CI -5.9, 3.5) | -0.5 (95%CI -4.5, 3.4) |
|  | Male | 15-24 | -2.2 (95%CI -6, 1.6) | -3.4 (95%CI -8.4, 1.6) |
|  | Male | 25-34 | -5.7 (95%CI -15.5, 4.1) | -6.2 (95%CI -15.1, 2.7) |
|  | Male | 35-44 | -1.7 (95%CI -8.2, 4.9) | 0.9 (95%CI -4.5, 6.3) |
| **Early Non-Primary, Non-Secondary Syphilis** | Female | 15-24 | -9.2 (95%CI -20.8, 2.4) | -6.9 (95%CI -15.1, 1.2)* |
|  | Female | 25-34 | -9.9 (95%CI -24.1, 4.2) | -8.2 (95%CI -19.6, 3.1) |
|  | Female | 35-44 | -3.3 (95%CI -9.4, 2.8) | -3.2 (95%CI -8.2, 1.9) |
|  | Male | 15-24 | -1.8 (95%CI -5.1, 1.5) | -3.9 (95%CI -7.6, -0.2)** |
|  | Male | 25-34 | -8.7 (95%CI -18.1, 0.7)* | -13.1 (95%CI -23.1, -3)** |
|  | Male | 35-44 | -4.8 (95%CI -10.3, 0.8)* | -6.1 (95%CI -12.1, -0.1)** |

*Values are Average Treatment Effects among the treated (ATT) across all states and years in the analysis and can be interpreted as the difference in STD rates (cases per 100,000) attributable to the adoption of Medicaid expansion. Values are rounded to the nearest first decimal place.*
*\*\* Indicates ATT are statistically significant at 95% of confidence, and \* indicates statistical significance at 90% confidence.*

For gonorrhea, we found significant associations among females and males aged 24-34 years. ME was associated with a reduction of 71 (95%CI −36, −5) and 51 (95%CI −92, −11) per 100,000 among females and males, respectively. These changes equated to a reduction of 21.1% and 10.9% in the average rate of gonorrhea over the 2014-2022 period. The magnitude of change increased with the length of exposure although the trend of change depicted a slight change of direction towards the end for both females and males (Appendix 2, pgs. 14 and 17). In addition, we observed a reduction in the precision of the estimates as the length of exposure increased, but the change was more marked among females than men (Appendix 2, pgs. 14 and 17). From the sensitivity analysis, we found similar effects: significant ?reductions? among males and females aged 15-25 years, but the parallel trend assumption did not hold (Appendix 2, pgs. 13 and 16, respectively). We did not find significant associations among the remaining demographic groups for gonorrhea.

For primary and secondary syphilis, the overall effects indicated no significant associations between ME and lower rates, for all demographic groups in both the main and sensitivity analyses. We found that the magnitude of the effect increased with the length of exposure, but the uncertainty surrounding the estimates was large (Appendix 2, pgs. 19-24). Further, among the 2021 treatment-group (i.e., treatment length of one year) we found evidence of ME being associated with increases in syphilis rates, among females and males aged 35-44 and males aged25-34 (Appendix 3).

For early non-primary non-secondary syphilis, our main analysis showed no significant overall effects. However, from the sensitivity analysis we found significant associations among man of all three age groups. We found that ME was associated with a reduction of 4 (95%CI −8, −0.2) cases per 100,000 of among males aged 15-24, a reduction of 13 (95%CI −23, −3) among males aged 25-34 years, and a reduction of 6 (95%CI −12, −0.1) among males aged 35-44 years. We found that as the length of exposure increased, both the magnitude of effect and the estimates’ uncertainty increased for all age groups (Appendix 2, pgs. 10-12). We did not find significant associations for any other demographic group for early non-primary non-secondary syphilis.

## Discussion

We found robust evidence of ME and decreased STD rates of varying magnitudes. ME was associated with lower reported rates of chlamydia in the 25-34 females across all treatment groups, gonorrhea in the 25-34 females and males across all treatment groups, and early syphilis among males of all ages but only among immediate-expansion states. We found no significant associations between ME and increased STD rates across any demographic groups. Our sensitivity results were mainly consistent with the main analysis. Even in the case of early non-primary non-secondary syphilis among males, the results from the main analysis are consistent in direction and magnitude with the significant associations found in the sensitivity analysis.

Our hypothesized causal pathway was that the increased insurance coverage would lead to increases in healthcare utilization, particularly in screening and treatment, which in turn could lead to a reduction in cases, under the assumption that the surveillance system’s case identification capacity remains relatively unaltered. Medicaid pays for a higher proportion of STD-related visits (among all visits) than non-STD-related,^36^ creating an opportunity to increase utilization in STD-related services for newly insured people, and there’s prior evidence of increases in utilization following ME adoption, particularly among non-White women.^37^ Still, there are important barriers to achieve a universal reductions in STD rates. First, risk-perception and clinical manifestations of diseases play a crucial role in care seeking behavior and timing.^38,39^ Additionally, concerns about confidentiality and stigma could further deter people from seeking care, particularly among historically marginalized populations.^40^ Second, utilization levels for STI Clinics remains steady in the post ME era, particularly among racial and sexual minorities,^41^ who are also more likely to be uninsured, even in expansion states,^42^ and present high price-elasticity for STD-related clinic visits.^43^ Third, provider’s adherence to screening and treatment guidelines is crucial to prevent infections spreading.^44^

There are important barriers to healthcare access that the broadening of insurance eligibility criteria might reduce but cannot fully solve. These barriers have differential effects across demographics groups – due to social determinants of health such as sexual orientation, sex, race, income, among others^14,15,45^ – which in turn have differential effects over sexual networks and sexually transmitted infections spreading.^46^ Consistent with our hypotheses, we found evidence of ME being more strongly associated with reductions in STD rates in females than males, potentially due to greater knowledge about STDs and having a greater likelihood of seeking care.^31,47^ Similarly, the evidence for chlamydia and gonorrhea showed a negative association between ME and rates, whereas the estimates for both syphilis outcomes showed more uncertainty leading to non-significant results. We believe this could result from chlamydia and gonorrhea being more common, resulting in greater statistical power to find differences, but it could also be a reflection of screening practices (i.e., the need of two laboratory test to confirm a case^23,35^), providers’ adherence to screening guidelines, as well as individuals’ fear of stigma and discrimination that could prevent or delay seeking care.^48,49^

We observed a few examples of heterogeneous effects across treatment groups. Specifically, we found that ME was associated with increases in cases of primary and secondary syphilis (females and males aged 35-44 and males aged 25-34) and early non-primary, non-secondary syphilis (females aged 25-34 and 35-44) for the 2021 treatment group (Appendix 3) rather than decreases (for chlamydia and gonorrhea). While there were many fewer syphilis cases (only Oklahoma and Missouri adopted ME in2021) and the estimates should be interpreted with caution, these findings show that increased access to testing might increase reported cases in the short term, prior to aiding in its reduction. This seems to be a phenomenon specific to syphilis and might be associated with a longer time from infection to treatment-seeking in syphilis compared to chlamydia and gonorrhea.^50,51^ In line with this, our assessment of the ATT trends over time indicates that states with longer durations of ME are associated with significant reductions in STD rates. Thus, it is possible that it is still too soon to observe clear signals of reductions across all notifiable STD and demographic groups.

This study has limitations. We assumed the treatment was applied to all units similarly. An alternative analytic strategy could have categorized ME in terms of the completeness of its implementation to obtain a proxy of treatment strength.^52^ As a natural experiment framework, there is a possibility of residual time-varying cofounding. We attempted to minimize this in three ways: by adding time-varying covariates, by stratifying the analysis by demographic characteristics that are relevant in both healthcare seeking behaviors and clinical treatment guidelines, and by using a statistical method that’s robust to group- and time-effect heterogeneity. However, it is possible that some residual, unobserved confounding persists.

## Conclusions

Medicaid expansion was significantly associated with decreased case reporting in some age-disease groups, particularly among people younger than 35 years. The heterogeneity in our results may have resulted from differential care seeking and utilization behavior between STDs and age groups due to differences in symptomology and clinical recommendations. Differences in both care seeking behavior and provider’s practices play an important role in the translation from higher care eligibility to disease spreading control. This study expands our understanding of how insurance coverage affects health outcomes and provides hypothesis for further investigation in possible causal pathways.

## Data Availability

All data produced are available online at: https://www.cdc.gov/nchhstp/divisions/std-prevention.html and https://www.census.gov/programs-surveys/acs/data.html

https://www.cdc.gov/nchhstp/divisions/std-prevention.html

## Supplemental material

### Appendix 1

Averaged time-series of notifiable Sexually Transmitted Diseases cases per 100,000 people across states that adopted Medicaid expansion (ME) in 2014 (immediate expansion) and those who had not adopted ME as of 2022 (no expansion), stratified by sex and age groups and not adjusted for covariates, from 2007 to 2022.

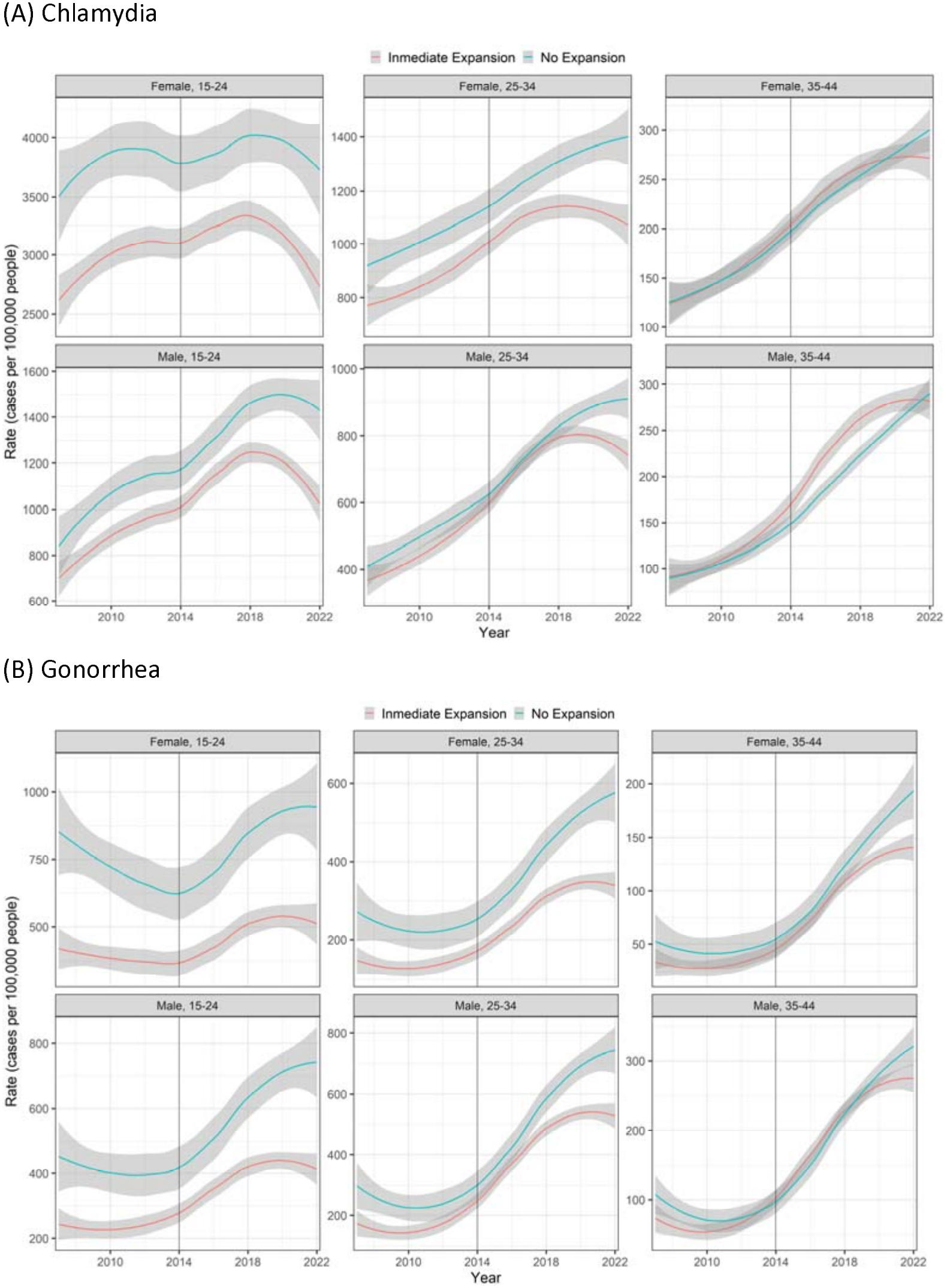
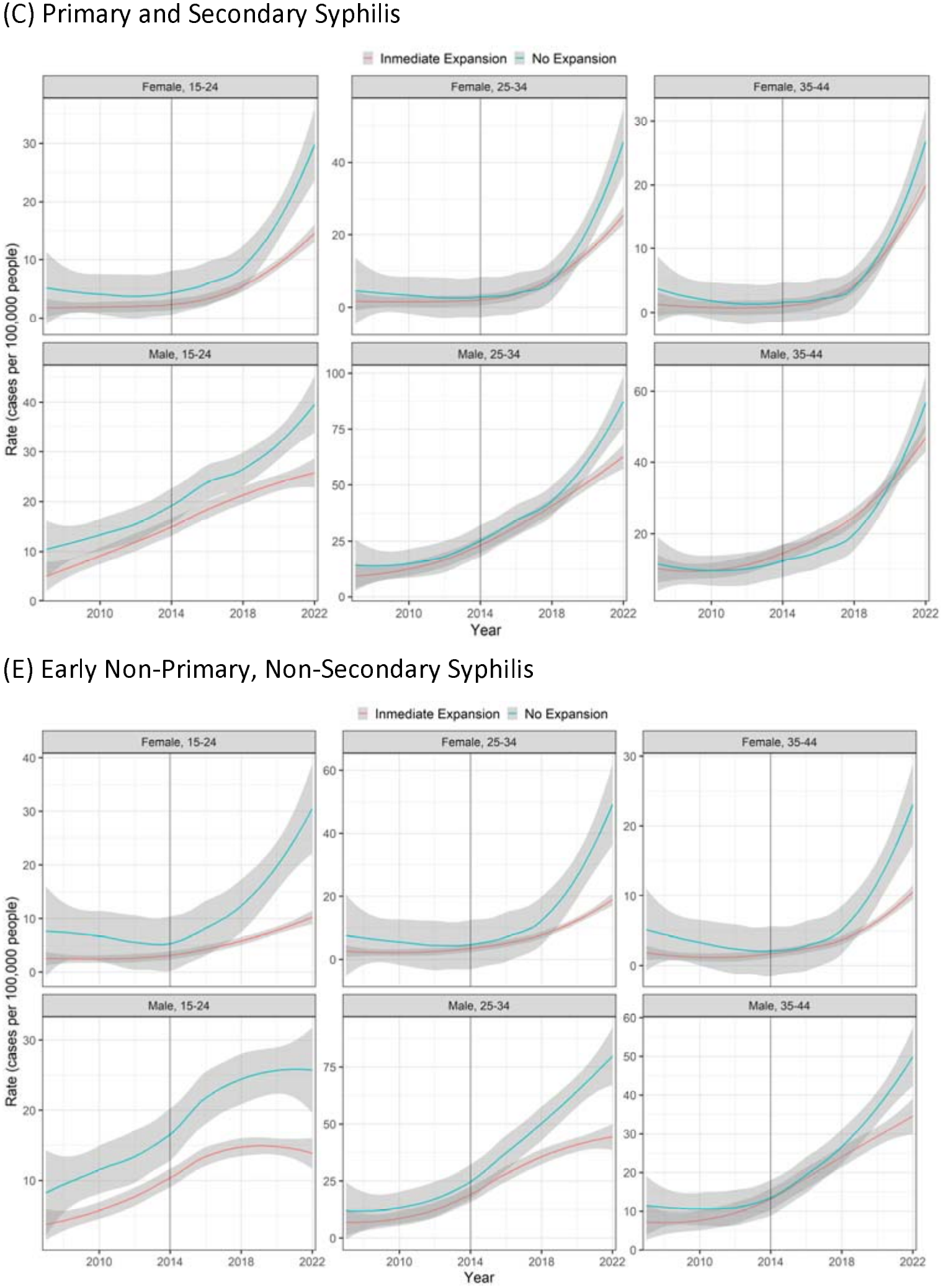
Black vertical line shows the year of immediate Medicaid expansion, 2014. Smooth lines created by averaging the time-series of states group by Medicaid expansion status using the locally estimated scatterplots smoothing (LOESS) method. The trends shown in these plots have not been adjusted by covariates and the confidence intervals do not represent statistical test but the variability within each LOESS curve. These aim to broadly describe the trajectory of STI rates over time.

### Appendix 2

Association between Medicaid expansion (ME) and rates of notifiable Sexually Transmitted diseases across sex and age group combinations, estimated in models that included all states despite year of ME adoption (between 2014 and 2021; i.e., staggered implementation) and excluding states that adopted ME between 2015 and 2022 (i.e., delayed-expansion states). For each model we present the average treatment effect (ATT) aggregated by length of exposure (panel to the left-hand side) and by year of ME adoption (i.e., group of treatment; right-hand side panel).

*External document, “ATT_all.PDF”.*

### Appendix 3

Association between Medicaid expansion (ME) and rates of notifiable Sexually Transmitted diseases across sex and age group combinations, by treatment group (i.e., year of ME adoption).

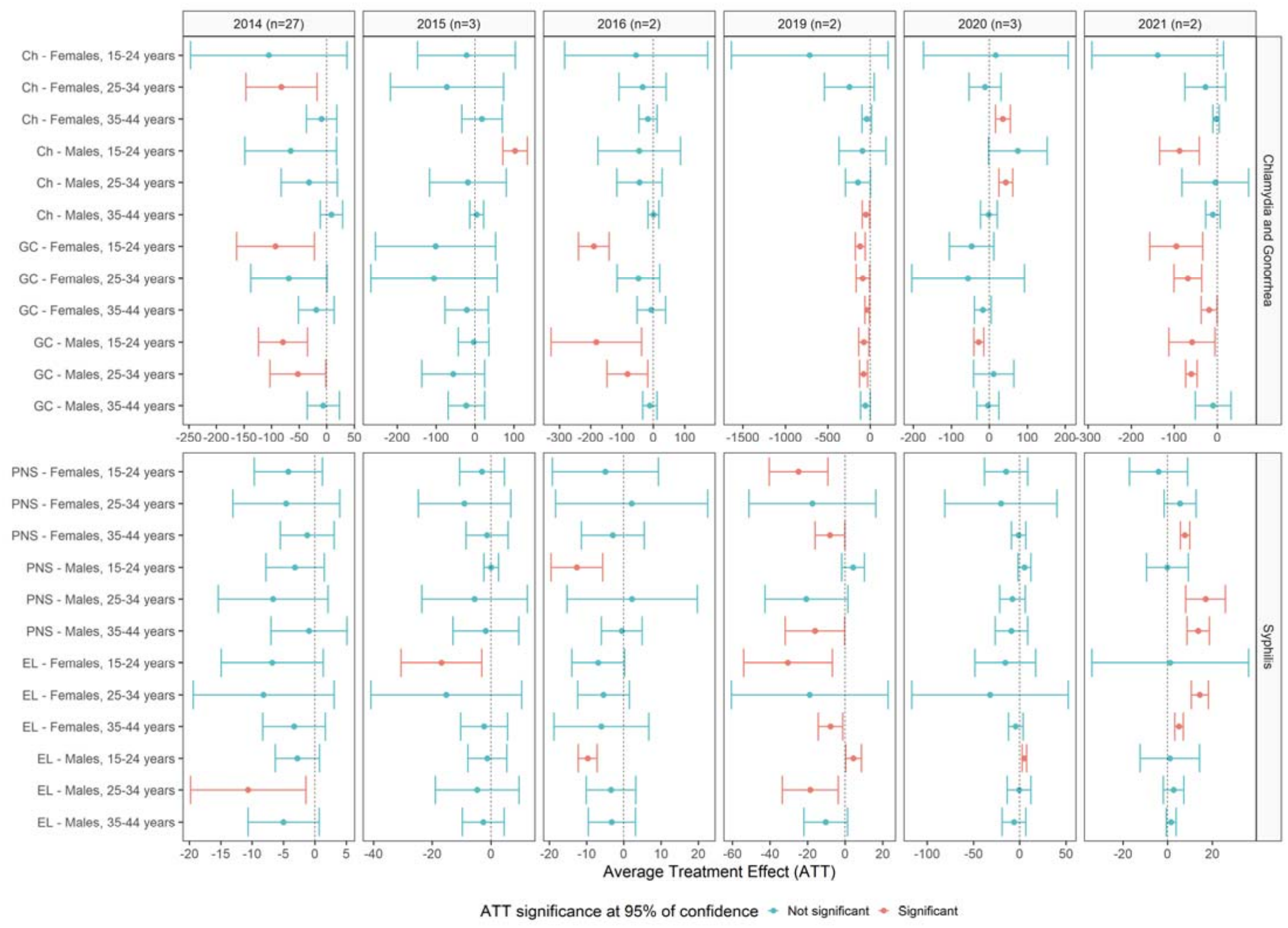
Ch – Chlamydia, GC – Gonorrhea, PNS – Primary and secondary syphilis, EL – Early non-primary non-secondary syphilis. Each plot is labeled with the year of treatment initiation (i.e., Medicaid expansion adoption) and the number of states in the group.

## Notes

### Competing Interest Statement

The authors have declared no competing interest.

### Author Declarations

CDC Atlas for STD Rates; https://www.cdc.gov/nchhstp/divisions/std-prevention.html U.S. Census Bureau, American Community Survey; https://www.census.gov/programs-surveys/acs/data.html

## References

1. Affordable Care Act. Public Law 111-148. U.S.C. (2010).

2. Mitchell, A. Overview of the ACA Medicaid Expansion. (2021).

3. Centers for Disease Control and Prevention. Sexually Transmitted Infections Surveillance 2023. https://www.cdc.gov/sti-statistics/annual/technical-notes.html (2024).

4. Leichliter, J. S., Haderxhanaj, L. T. & Obafemi, O. A. Increasing STI among adolescents in the United States. *Lancet Child Adolesc*. Health 5, 609–611 (2021).

5. Sukhija-Cohen, A. C., Beymer, M. R., Engeran-Cordova, W. & Bolan, R. K. From Control to Crisis: The Resurgence of Sexually Transmitted Diseases. Sex. Transm. Dis. 46, e8–e10 (2019).

6. Deal, C., Cates, W., Peeling, R. & Wald, A. Long-term Clinical Sequelae of Sexually Transmitted Infections in Women1. Emerg. Infect. Dis. 10, e2 (2004).

7. Allan-Blitz, L.-T. & Klausner, J. D. The Impacts and Consequences of Sexually Transmitted Infections in the United States. Sex. Transm. Dis. 10.1097/OLQ.0000000000002126 (2024) doi:10.1097/OLQ.0000000000002126.

8. Kumar, S., Chesson, H. W., Spicknall, I. H., Kreisel, K. M. & Gift, T. L. The Estimated Lifetime Medical Cost of Chlamydia, Gonorrhea, and Trichomoniasis in the United States, 2018. Sex. Transm. Dis. 48, 238 (2021).

9. Haley, D. F. et al. Neighborhood Health Care Access and Sexually Transmitted Infections among Women in the Southern United States: A Cross-Sectional Multilevel Analysis. Sex. Transm. Dis. 45, 19–24 (2018).

10. Lee, K. et al. Estimation of the Lifetime Quality-Adjusted Life Years (QALYs) Lost Due to Syphilis Acquired in the United States in 2018. Clin. Infect. Dis. Off. Publ. Infect. Dis. Soc. Am. 76, e810 (2022).

11. Chesson, H. W. et al. The Estimated Direct Lifetime Medical Costs of Sexually Transmitted Infections Acquired in the United States in 2018. Sex. Transm. Dis. 48, 215–221 (2021).

12. Gordon, S. H., Sommers, B. D., Wilson, I., Galarraga, O. & Trivedi, A. N. The Impact of Medicaid Expansion on Continuous Enrollment: a Two-State Analysis. J. Gen. Intern. Med. 34, 1919–1924 (2019).

13. Goldman, A. L. & Sommers, B. D. Among Low-Income Adults Enrolled In Medicaid, Churning Decreased After The Affordable Care Act. Health Aff. (Millwood) 39, 85–93 (2020).

14. Dickman, S. L., Himmelstein, D. U. & Woolhandler, S. Inequality and the health-care system in the USA. The Lancet 389, 1431–1441 (2017).

15. Johar, M., Soewondo, P., Pujisubekti, R., Satrio, H. K. & Adji, A. Inequality in access to health care, health insurance and the role of supply factors. Soc. Sci. Med. 213, 134–145 (2018).

16. Lanier, P. et al. Prenatal Syphilis Screening Among Medicaid Enrollees in 6 Southern States. Am. J. Prev. Med. 62, 770–776 (2022).

17. Lewis, R. et al. Healthcare Access and Utilization Among Persons Who Inject Drugs in Medicaid Expansion and Nonexpansion States: 22 United States Cities, 2018. J. Infect. Dis. 222, S420–S428 (2020).

18. Gai, Y. & Marthinsen, J. Medicaid Expansion, HIV Testing, and HIV-Related Risk Behaviors in the United States, 2010-2017. Am. J. Public Health 109, 1404–1412 (2019).

19. Baugher, A. R. et al. Health Care Coverage and Preexposure Prophylaxis (PrEP) Use Among Men Who Have Sex With Men Living in 22 US Cities With vs Without Medicaid Expansion, 2017. Am. J. Public Health 111, 743–751 (2021).

20. Ginossar, T. et al. Early Impact of the Patient Protection and Affordable Care Act on People Living With HIV: A Systematic Review. J. Assoc. Nurses AIDS Care 30, 259–269 (2019).

21. Fayaz Farkhad, B., Holtgrave, D. R. & Albarracín, D. Effect of Medicaid Expansions on HIV Diagnoses and Pre-Exposure Prophylaxis Use. Am. J. Prev. Med. 60, 335–342 (2021).

22. Centers for Disease Control and Prevention. NCHHSTP AtlasPlus. https://www.cdc.gov/nchhstp/about/atlasplus.html.

23. Centers for Disease Control and Prevention. STI Case Definitions in Effect During 2023. https://www.cdc.gov/sti-statistics/media/pdfs/2024/10/CaseDefinitions2023.pdf (2024).

24. KFF. Status of State Action on the Medicaid Expansion Decision. KFF https://www.kff.org/health-reform/state-indicator/state-activity-around-expanding-medicaid-under-the-affordable-care-act/ (2022).

25. Harling, G., Subramanian, S., Bärnighausen, T. & Kawachi, I. Socioeconomic disparities in sexually transmitted infections among young adults in the United States: examining the interaction between income and race/ethnicity. Sex. Transm. Dis. 40, 575–581 (2013).

26. Tapp, J. & Hudson, T. Sexually Transmitted Infections Prevalence in the United States and the Relationship to Social Determinants of Health. Nurs. Clin. North Am. 55, 283–293 (2020).

27. Seiler, N. et al. Medicaid, Sexually Transmitted Infections, and Social Determinants of Health. Sex. Transm. Dis. 51, 33–37 (2024).

28. US Census Bureau. American Community Survey (ACS). The United States Census Bureau https://www.census.gov/programs-surveys/acs.

29. Wang, G., Hamad, R. & White, J. S. Advances in Difference-in-differences Methods for Policy Evaluation Research. Epidemiol. Camb. Mass 35, 628–637 (2024).

30. Callaway, B. & Sant’Anna, P. H. C. Difference-in-Differences with multiple time periods. J. Econom. 225, 200–230 (2021).

31. Llata, E. Demographic, Behavioral, and Clinical Characteristics of Persons Seeking Care at Sexually Transmitted Disease Clinics — 14 Sites, STD Surveillance Network, United States, 2010–2018. MMWR Surveill. Summ. 70, (2021).

32. KFF. Medicaid Enrollees by Age. KFF https://www.kff.org/medicaid/state-indicator/medicaid-enrollees-by-age/ (2021).

33. Murray Horwitz, M. E., Pace, L. E. & Ross-Degnan, D. Trends and Disparities in Sexual and Reproductive Health Behaviors and Service Use Among Young Adult Women (Aged 18– 25 Years) in the United States, 2002–2015. Am. J. Public Health 108, S336–S343 (2018).

34. Keller, L. H. Reducing STI Cases: Young People Deserve Better Sexual Health Information and Services. Guttmacher Policy Rev. 23, (2020).

35. Workowski, K. A. et al. Sexually Transmitted Infections Treatment Guidelines, 2021. MMWR Recomm. Rep. Morb. Mortal. Wkly. Rep. Recomm. Rep. 70, 1–187 (2021).

36. Pearson, W. S., Spicknall, I. H., Cramer, R. & Jenkins, W. D. Medicaid Coverage of Sexually Transmitted Disease Service Visits. Am. J. Prev. Med. 57, 51–56 (2019).

37. Unger, E. S., McConnell, M., Austin, S. B., Rosenthal, M. B. & Agénor, M. Examining the Association Between Affordable Care Act Medicaid Expansion and Sexually Transmitted Infection Testing Among U.S. Women. Womens Health Issues Off. Publ. Jacobs Inst. Womens Health 34, 14–25 (2024).

38. ten Hoor, G. A. et al. Predictors of Chlamydia Trachomatis testing: perceived norms, susceptibility, changes in partner status, and underestimation of own risk. BMC Public Health 16, 55 (2016).

39. Malek, A. M., Chang, C.-C. H., Clark, D. B. & Cook, R. L. Delay in Seeking Care for Sexually Transmitted Diseases in Young Men and Women Attending a Public STD Clinic. Open AIDS J. 7, 7–13 (2013).

40. Katz, K. A., Raymond, H. F., Bernstein, K. T. & Klausner, J. D. Knowledge, Attitudes, and Practices Regarding Syphilis Screening Among Men Who Have Sex With Men in San Francisco. Sex. Transm. Dis. 40, 318–322 (2013).

41. Mehtani, N. J. et al. Three Years Post–Affordable Care Act Sexually Transmitted Disease Clinics Remain Critical Among Vulnerable Populations. Am. J. Prev. Med. 55, 111–114 (2018).

42. Montgomery, M. C. et al. Insurance coverage and utilization at a sexually transmitted disease clinic in a Medicaid expansion state. Sex. Transm. Dis. 44, 313–317 (2017).

43. Rietmeijer, C. A. et al. Trends in clinic visits and diagnosed Chlamydia trachomatis and Neisseria gonorrhoeae infections after the introduction of a copayment in a sexually transmitted infection clinic. Sex. Transm. Dis. 32, 243–246 (2005).

44. Navale, S. M., Meyerson, B. E., Ohmit, A. & Gillespie, A. Understanding sexually transmitted infection screening and management in Indiana community health centers. Sex. Transm. Dis. 41, 684–689 (2014).

45. Chang, B. A., Pearson, W. S. & Owusu-Edusei, K. Correlates of county-level nonviral sexually transmitted infection hot spots in the US: application of hot spot analysis and spatial logistic regression. Ann. Epidemiol. 27, 231–237 (2017).

46. Barger, A. C. et al. Sexually transmitted infections in the Delta Regional Authority: significant disparities in the 252 counties of the eight-state Delta Region Authority. Sex. Transm. Infect. 94, 611–615 (2018).

47. Burrell, C. N., Sharon, M. J., Bassler, J. & Davidov, D. M. Gender Differences in Sexual Health Knowledge Among Emerging Adults in Acute-Care Settings. J. Am. Osteopath. Assoc. 119, 289–298 (2019).

48. Lichtenstein, B. Stigma as a barrier to treatment of sexually transmitted infection in the American deep south: issues of race, gender and poverty. Soc. Sci. Med. 57, 2435–2445 (2003).

49. Rzepa, T., Zaba, R. & Silny, W. Management of the stressful stigma attached to sexually transmitted disease (preliminary report). Ginekol. Pol. 82, 675–679 (2011).

50. Kreisel, K. M., Weston, E. J., St. Cyr, S. B. & Spicknall, I. H. Estimates of the Prevalence and Incidence of Chlamydia and Gonorrhea Among US Men and Women, 2018. Sex. Transm. Dis. 48, 222–231 (2021).

51. Spicknall, I. H., Kreisel, K. M. & Weinstock, H. S. Estimates of the Prevalence and Incidence of Syphilis in the United States, 2018. Sex. Transm. Dis. 48, 247 (2021).

52. Simon, K., Soni, A. & Cawley, J. The Impact of Health Insurance on Preventive Care and Health Behaviors: Evidence from the First Two Years of the ACA Medicaid Expansions. J. Policy Anal. Manag. J. Assoc. Public Policy Anal. Manag. 36, 390–417 (2017).

